# An IVS-based sensitization workflow for clinical trial immunomonitoring: detection sensitivity of IFN-γ ELISpot and multicolor ICS with fit-for-purpose characterization of ICS

**DOI:** 10.64898/2026.11.27.26369131

**Authors:** Min Tang, Jiaona Guang, Ming Ni, Ziwei Zhang, Tong Yan, Yikun Zhang, Xiaoliang Zhai, Hongxu Cao, Pengyang Fan, Ning Zhang, Xueting Cheng, Zhen Zhang, Lijie Jiang, Zhenyuan Cui, Kaitong Li

## Abstract

**Background:** Therapeutic cancer vaccines, including individualized mRNA neoantigen vaccines, are evaluated primarily by cellular rather than humoral immunity. However, direct ex vivo assays frequently miss low-frequency antigen-specific T cells, which is why both the Moderna and BioNTech clinical programs introduced in vitro stimulation (IVS) before readout. Cellular immune endpoints are increasingly required in clinical trials of vaccines, immuno-oncology agents and cell therapies, yet their low-frequency signals are highly sensitive to assay sensitivity and to standardized procedures. In this study, we quantified the gain in detection sensitivity conferred by IVS for two mainstream readouts — IFN-γ ELISpot and multicolor intracellular cytokine staining (ICS) — and subsequently completed a methodological validation of the ICS platform, whose strength is phenotypic resolution, with the aim of providing a transferable framework for sample handling and reporting in multicenter cellular immunomonitoring.

**Methods:** Cryopreserved peripheral blood mononuclear cells (PBMC) from healthy donors were expanded for 10–14 days with peptide antigens plus IL-2 (Poly-I:C was added in some conditions). For ELISpot, paired well images from the same donor were compared ex vivo and after expansion: ex vivo wells were seeded with 2 × 10^5 cells per well, and expanded cells were plated across a gradient of 1 × 10^5 down to 1.25 × 10^4 cells per well. Antigens covered a negative control, the Melan A single peptide, a CMV peptide pool and its five constituent single peptides, CEFX, CPI and anti-CD3, and two expansion conditions (CMV and CMV + Poly-I:C) were compared. For ICS, IFN-γ, TNF-α, IL-2, IL-4, IL-5 and IL-13 were measured in CD8+ and CD4+ T cells together with T-cell memory phenotyping; precision, specificity and 24 h post-staining stability were evaluated against prespecified acceptance criteria (intra-assay CV ≤30%; positive control ≥3 × the negative control with an absolute difference ≥0.05%). On the ELISpot side, the CMV pool and its single peptides served as a weak-positive / single-peptide hierarchy model; on the ICS side, the CEFX peptide pool served as the stimulating antigen. The distinct purposes of the two antigen systems are set out in Section 2.2.

**Results:** In paired ELISpot well images, a CMV-weak-positive donor responded at 55–72 SFU/well ex vivo, rising to approximately 800 SFU/well at 5 × 10^4 cells and approximately 1000 SFU/well at 1 × 10^5 cells after expansion (approximately 11–18-fold), whereas Melan A-negative and negative-control wells remained at 0–7 SFU/well under both conditions. In two CMV-positive donors, expansion resolved pooled-peptide signals into a single-peptide hierarchy: for PBMC 111, CMV-1/2/3 reached 510–692, CMV-4 253–316 and CMV-5 only 57–109 SFU/well, while the ex vivo pool gave only 118–138 SFU/well; PBMC 109 was dominated by CMV-2 and CMV-5 (95–260 SFU/well). In the CMV-pool-negative donor PBMC 114, all CMV single peptides remained at 0–2 SFU/well after expansion, while the CD3 positive control stayed at 101–319 SFU/well. On the ICS side, CEFX-specific CD8+ TNF-α+ and IFN-γ+ frequencies in donor KB113 rose from 0.26% and 0.23% ex vivo to 7.94% and 5.91% after expansion (approximately 30-fold and 26-fold), with negative controls of only 0.32% and 0.03%, thereby meeting the specificity criterion. Three independent samples, each expanded three times with three replicate measurements after each expansion, yielded 27 ICS readings; intra-assay CV was 0.63–16.41%, memory-subset CV 5.91–15.49%, and the CV for acquisition delayed by 24 h after staining was 6.97–17.70%, with no appreciable difference from the non-delayed group.

**Conclusions:** Overall, IVS increased the detection sensitivity of both ELISpot and multicolor ICS by approximately one order of magnitude (approximately 10–20-fold for ELISpot and 26–30-fold for ICS), and did so with substantially fewer cells seeded per well after expansion (Fig. 3B–D: from 20w ex vivo down to 2w–3w), without converting CMV-negative individuals to positive; the ICS platform also met the prespecified precision and post-staining stability criteria. Provided that the acquisition time window and gating strategy are fixed, this combination can serve as a transferable workflow for cellular immunogenicity monitoring in therapeutic vaccine and immuno-oncology trials, offering an operational basis for sample-processing windows, gating and reporting standards in multicenter studies; prospective validation in longitudinal samples from vaccinated individuals is still required.

## 1. Introduction

Individualized mRNA neoantigen vaccines have moved from proof of concept to randomized clinical trials. In the phase 2b KEYNOTE-942 study, the individualized neoantigen therapy mRNA-4157 (V940, intismeran autogene) from Moderna/Merck, combined with pembrolizumab, reduced the risk of recurrence or death compared with pembrolizumab alone in patients with resected high-risk melanoma (21). The phase 1 KEYNOTE-603 study established its mechanism of action: neoantigen-specific T-cell responses were first measured directly ex vivo by IFN-γ ELISpot, while the phenotypic assignment and polyfunctionality of CD4+ and CD8+ responses were characterized by intracellular cytokine staining after restimulation of in vitro–expanded cells (7). In the BioNTech/Roche autogene cevumeran program, ex vivo IFN-γ ELISpot was used to define immune responders after resection of pancreatic ductal adenocarcinoma and correlated with delayed recurrence (17); vaccine-induced long-lived functional CD8+ clones were tracked by TCR sequencing and by flow-cytometric cytokine and degranulation readouts after in vitro neoantigen rechallenge (19). Most instructive is a phase 1 study in advanced solid tumors that explicitly compared ex vivo testing with “two weeks of in vitro stimulation followed by testing”: in paired samples, 105 neoantigen responses were detected after IVS versus only 45 ex vivo, more than doubling the detectable breadth of immunogenicity and revealing responses in patients whose T cells were undetectable ex vivo (12). Collectively, these clinical programs demonstrate that direct ex vivo readouts are often insufficiently sensitive for therapeutic vaccine immunomonitoring, and that antigen-driven in vitro expansion is increasingly being incorporated into immunogenicity strategies.

Importantly, regulatory expectations point to the same conclusion. China’s Technical Guideline for Clinical Trials of Active Immunotherapy Products for Oncology (Trial) (2023) lists antibody-, cytokine-, tetramer-, ELISpot- and flow cytometry–based methods as recommended and advises that at least two immunological methods be used to evaluate anti-tumor immune responses (14). China’s Technical Guideline for Clinical Trials of Vaccines (15), the FDA Guidance for Industry:

Clinical Considerations for Therapeutic Cancer Vaccines (6), the EMA Guideline on Clinical Evaluation of Vaccines (5) and WHO vaccine evaluation guidance (22) all require characterization of cell-mediated immunity, for example by quantifying antigen-specific T cells or their cytokine release. ELISpot counts cytokine-secreting cells but provides no phenotypic information. On the other hand, ICS resolves CD4/CD8 assignment, memory subsets and polyfunctionality, but is more sensitive to gating, viability dye and time to acquisition, and has a higher lower limit of quantification. The two are complementary rather than interchangeable (8,13). Accordingly, any expansion step inserted upstream of both readouts must have its sensitivity gain confirmed separately on each platform, and the more quantitative, more process-sensitive ICS platform must undergo methodological validation.

However, the analytical limitations introduced by an IVS step are considerable and poorly documented. A multicenter harmonization study by the Cancer Immunotherapy Consortium Immunoguidance Program (CIMT-CIP) showed that short-term in vitro culture can expand antigen-specific CD8+ T cells by several orders of magnitude, but that expansion is highly donor- and protocol-dependent (mean ELISpot expansion of 185.1 ± 238.5-fold in one antigen model); IVS also raises spontaneous IFN-γ production and thus markedly increases background; inter-laboratory CVs remain high (up to 84.6%); and, most critically, T cells present at very low or undetectable ex vivo frequencies cannot be reproducibly recovered after IVS (2). Harmonizing the IVS protocol can reduce inter-laboratory variability by approximately 20% (2). Modified protocols using IL-2, IL-15 and IL-21 for 10–14 days can yield high viability and strong, specific enrichment even from very low starting frequencies (16), and adding a TLR3 agonist (e.g., Poly-ICLC) can improve the detection of long peptides (18). An 11.7-fold gain in sensitivity has been reported when anti-CD28 and IL-2 co-stimulation is added during the ELISpot assay itself (20). Nonetheless, reports that simultaneously quantify the IVS-associated sensitivity gain on both ELISpot and ICS, and that complete a formal fit-for-purpose validation of ICS, remain lacking, and standardized reporting is widely recognized as an unmet need (1,10,11).

In this study, we therefore used well-characterized viral and tumor-associated surrogate antigens (CEFX, CMV, Melan A) in healthy donors as a model system, free of confounding by vaccination status, to answer two questions: first, how much IVS increases the antigen-specific signal detectable by ELISpot and by multicolor ICS, and whether this comes at the cost of specificity; second, whether multicolor ICS — whose advantage is phenotypic resolution — can meet prespecified precision, specificity and post-staining stability criteria in the post-IVS matrix. On the ELISpot side we present the sensitivity gain as paired well images and resolve responses at the single-peptide level; on the ICS side we build on this to complete the methodological validation. Notably, our group has separately reported a GLP-aligned fit-for-purpose bioanalytical validation of this three-cytokine human PBMC ELISpot panel (LOD/LLOQ, precision, linearity, robustness and sample-handling windows) (23); the present article does not repeat those validation data and evaluates only the detection sensitivity after IVS-mediated sensitization. The two articles are complementary.

## 2. Materials and Methods

### 2.1 Study Design and Samples

Cryopreserved PBMC from healthy donors were used; PBMC for the paired ELISpot well images had been cryopreserved immediately after collection (original annotations in Fig. 3B, 3C). Donors were classified a priori as “positive” or “negative” according to their direct ex vivo reactivity to the CEFX peptide pool and/or CMV peptides; donor identifiers used here are KB099, KB101, KB102, KB103, KB105, KB106, KB107, KB108, KB109, KB110, KB113 and KB114, with PBMC 109 / PBMC 111 / PBMC 114 used for the paired ELISpot well images. The study was approved by the Clinical Trial Ethics Committee of Shijiazhuang Hospital of Traditional Chinese Medicine (approval No. 25/04/04-01, dated 15 April 2025; and No. 25/04/04-03, dated 26 March 2026), and all donors provided written informed consent.

PBMC were isolated from healthy-donor peripheral blood and cryopreserved; before use they were thawed rapidly in a 37 °C water bath, washed with CTL-Wash™, resuspended in CTL-Test™ Medium, and counted with the fluorescence cell-counting function of the CTL ImmunoSpot analyzer. Culture and wash reagents (CTL-Test™ Medium, CTL-Wash™, L-glutamine, penicillin–streptomycin and related reagents; all from Cellular Technology Limited, CTL) were prepared in accordance with the manufacturer’s instructions and institutional standard operating procedures; sample acceptance requirements including viability are as described in our companion article (23).

The experiments comprised three modules: (i) optimization of IVS conditions and cell input; (ii) paired comparison of ELISpot detection sensitivity before and after IVS; and (iii) sensitivity evaluation and methodological validation of multicolor ICS after IVS. To facilitate comparison with the original well images, the suffix “w” denotes the number of 10^4 cells seeded per well (10w = 1 × 10^5 cells/well; 2.5w = 2.5 × 10^4 cells/well).

### 2.2 Antigens and Controls

#### Antigen systems, study nature and data de-identification

Two complementary antigen systems were used and must not be conflated. On the ELISpot side (Fig. 3, Section 3.2), a CMV peptide pool (CMV 1-5) and its five constituent single peptides served as a model for weak-positive signal amplification, single-peptide immunodominance hierarchy and maintenance of specificity in a negative donor, with CEFX, CPI and anti-CD3 run in parallel as controls. On the ICS side (Tables 1–4, Figs. 2, 4, 5 and the memory/function figure panels), the CEFX peptide pool served as the stimulating antigen. Accordingly, “CMV-positive / weak-positive / negative donor” always refers to the CMV antigen classification in the ELISpot well images, whereas all antigen-specific ICS readouts refer to CEFX. This was an in vitro methodological study conducted on blood collected from healthy donors; no prospective intervention was assigned to any subject, all donor identifiers are de-identified codes, and no precise ages, locations or identifiable medical histories are included.

**Figure 1.**
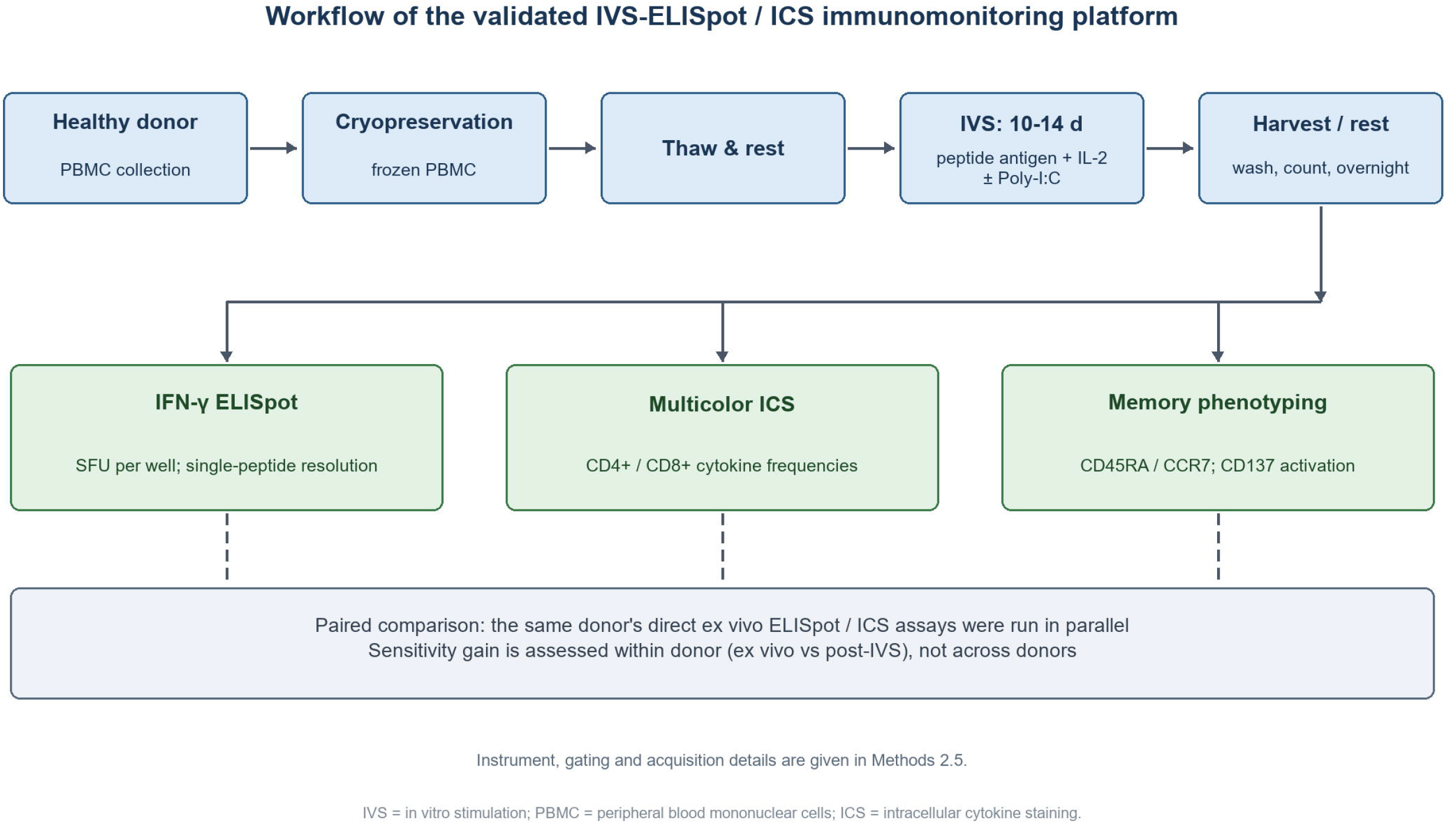
Workflow of the validated platform. PBMC from healthy donors were collected and cryopreserved; after thawing and resting, cells were stimulated repeatedly with peptide antigens for 10–14 days in the presence of IL-2 (Poly-I:C was added in parallel under the CMV-adjuvant condition), then harvested, washed, counted and rested overnight in cytokine-free medium before being distributed to IFN-γ ELISpot, multicolor ICS and T-cell memory phenotyping; the same donor sample was tested directly ex vivo in parallel for paired comparison.

**Figure 2.**
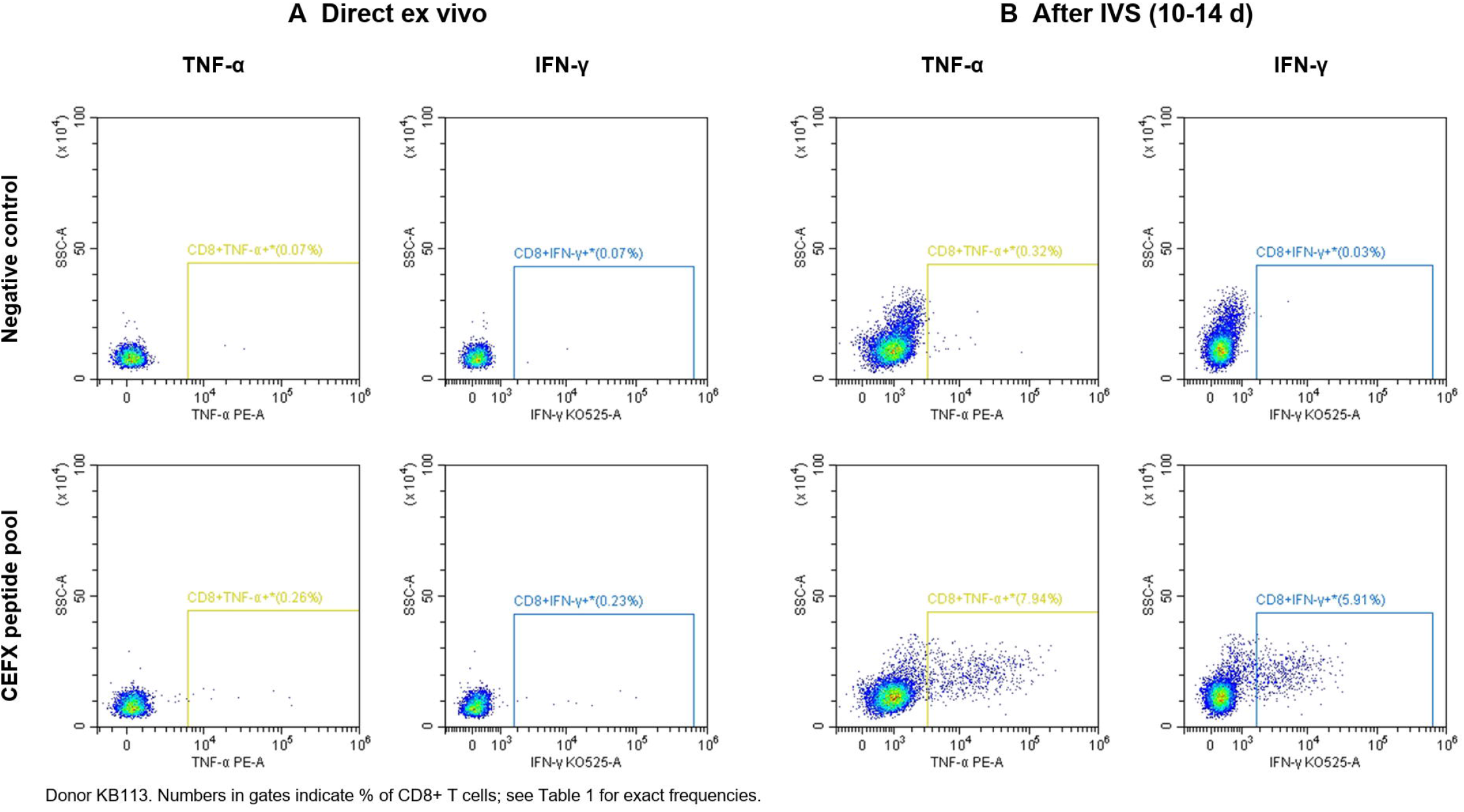
Representative flow-cytometric dot plots of CD8+ TNF-α and CD8+ IFN-γ in donor KB113, comparing short-term ex vivo stimulation with post-IVS stimulation and negative control with CEFX peptide pool stimulation. Quantitative frequencies are given in Table 1.

**Figure 3.**
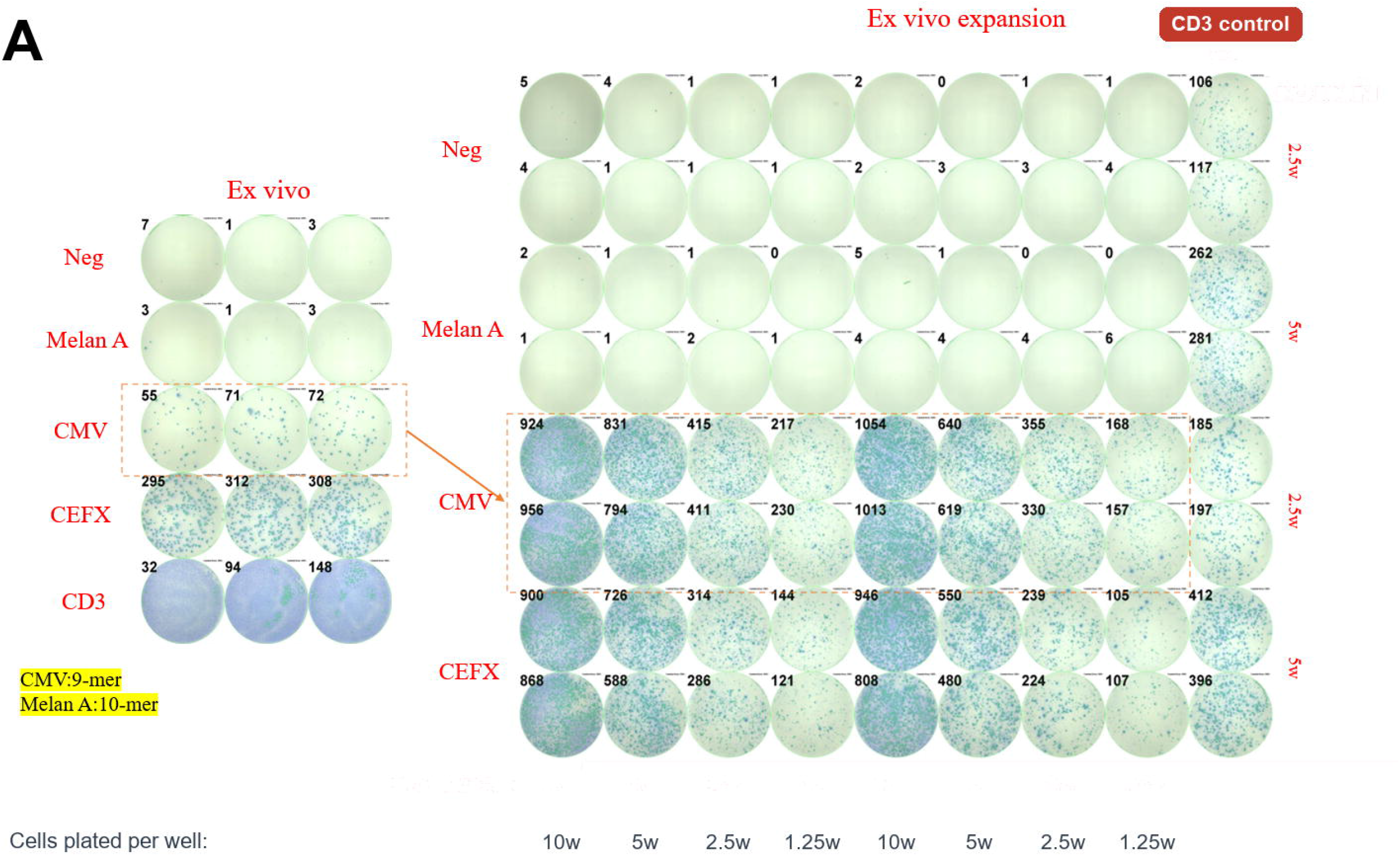
Paired IFN-γ ELISpot well images before and after IVS (four panels, A–D). **Figure 3A. Amplification of a weak-positive signal and the two expansion conditions.** Left: direct ex vivo results for the same donor (3 replicate wells, 20w per well). Right: well images after IVS under the “CMV + Poly-I:C stimulation” and “CMV stimulation” conditions. The vertically annotated 2.5w and 5w at the right of the figure are the cell numbers seeded per well for this CD3 positive-control column.

**Figure 3B.**
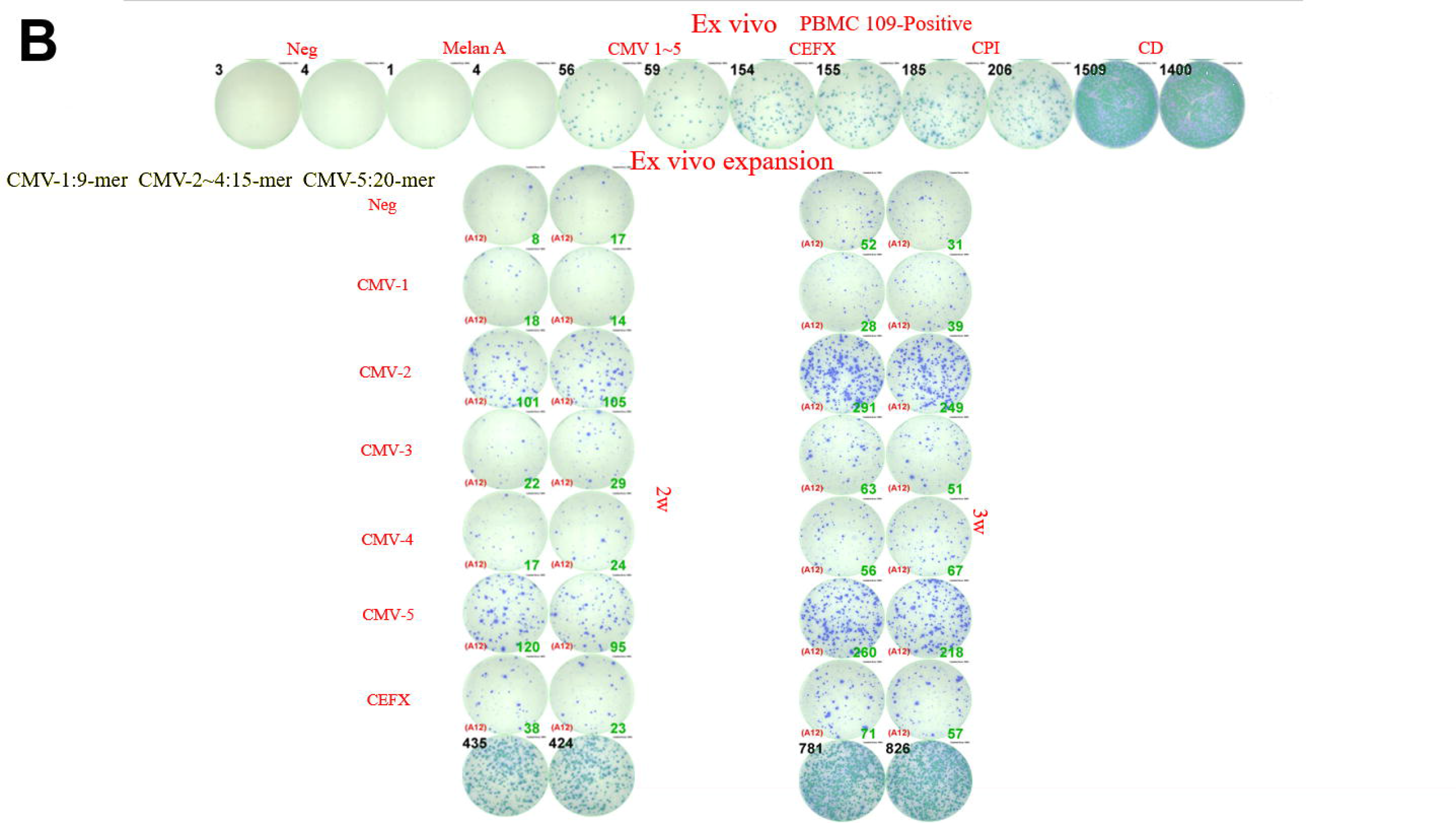
Pooled-peptide and single-peptide deconvolution for PBMC 109 (CMV positive). Upper row, ex vivo (20w per well). Lower row, post-IVS (left column 3w, right column 2w input; duplicate wells per condition). Yellow annotations give the single-peptide lengths; the PBMC used were cryopreserved immediately after collection.

**Figure 3C.**
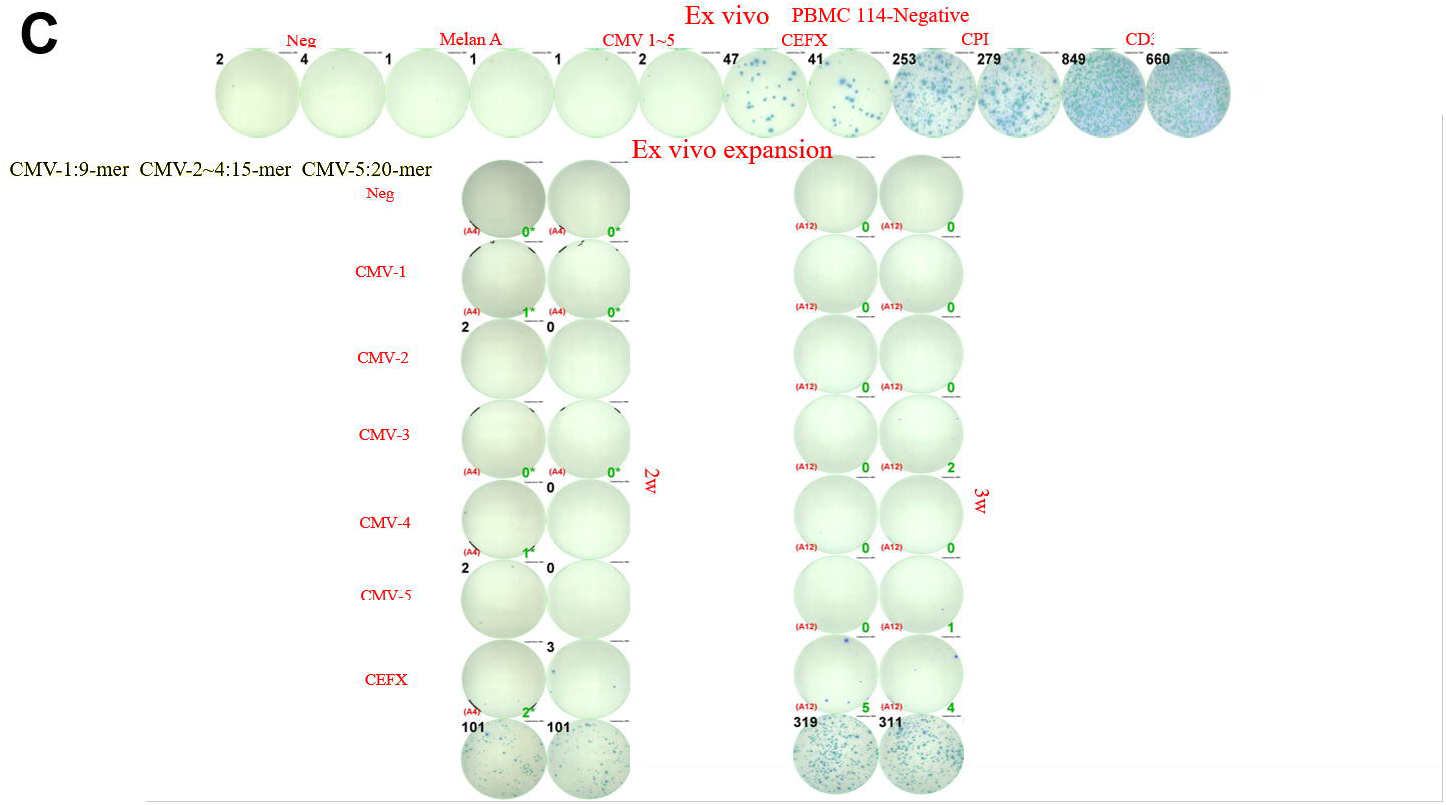
PBMC 114 (CMV 1-5 negative) remains negative after expansion. Upper row, ex vivo (20w per well). Lower row, post-IVS (left column 2w, right column 3w; duplicate wells). The PBMC used were cryopreserved immediately after collection.

**Figure 3D.**
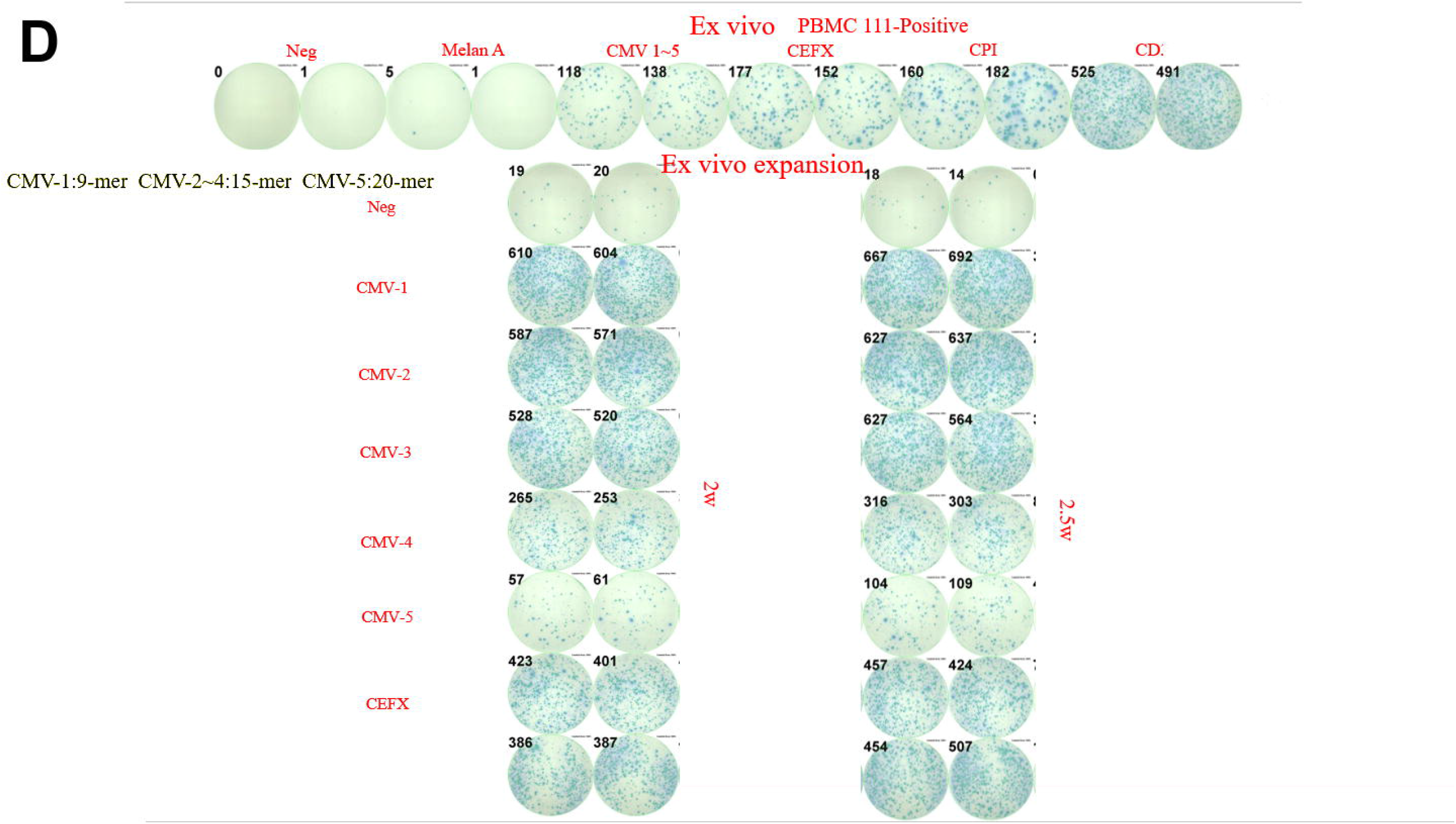
Single-peptide immunodominance hierarchy in PBMC 111 (CMV positive). Upper row, ex vivo (20w per well). Lower row, post-IVS (left column 2w, right column 2.5w; duplicate wells).

**Figure 4.**
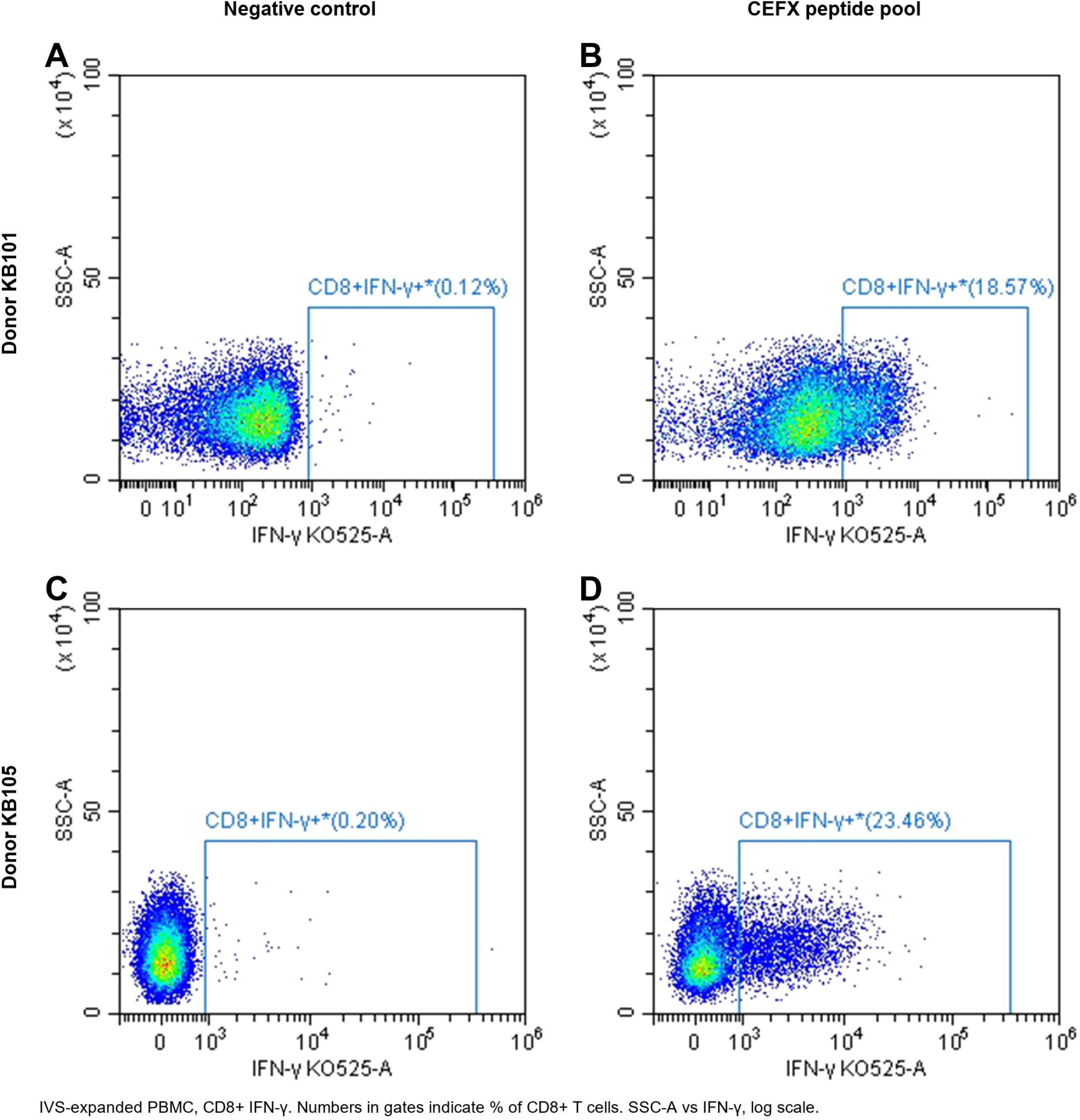
Representative post-IVS CD8+ IFN-γ function dot plots for donor KB101 (upper row) and KB105 (lower row) (4 panels, A–D). Left column, negative control; right column, CEFX peptide pool stimulation. The x-axis is IFN-γ (logarithmic scale) and the y-axis SSC-A; numbers inside the gates indicate the percentage of IFN-γ+ cells among CD8+ T cells. IFN-γ+ frequencies increased after CEFX pool stimulation compared with negative control (see Section 3.1).

**Figure 5.**
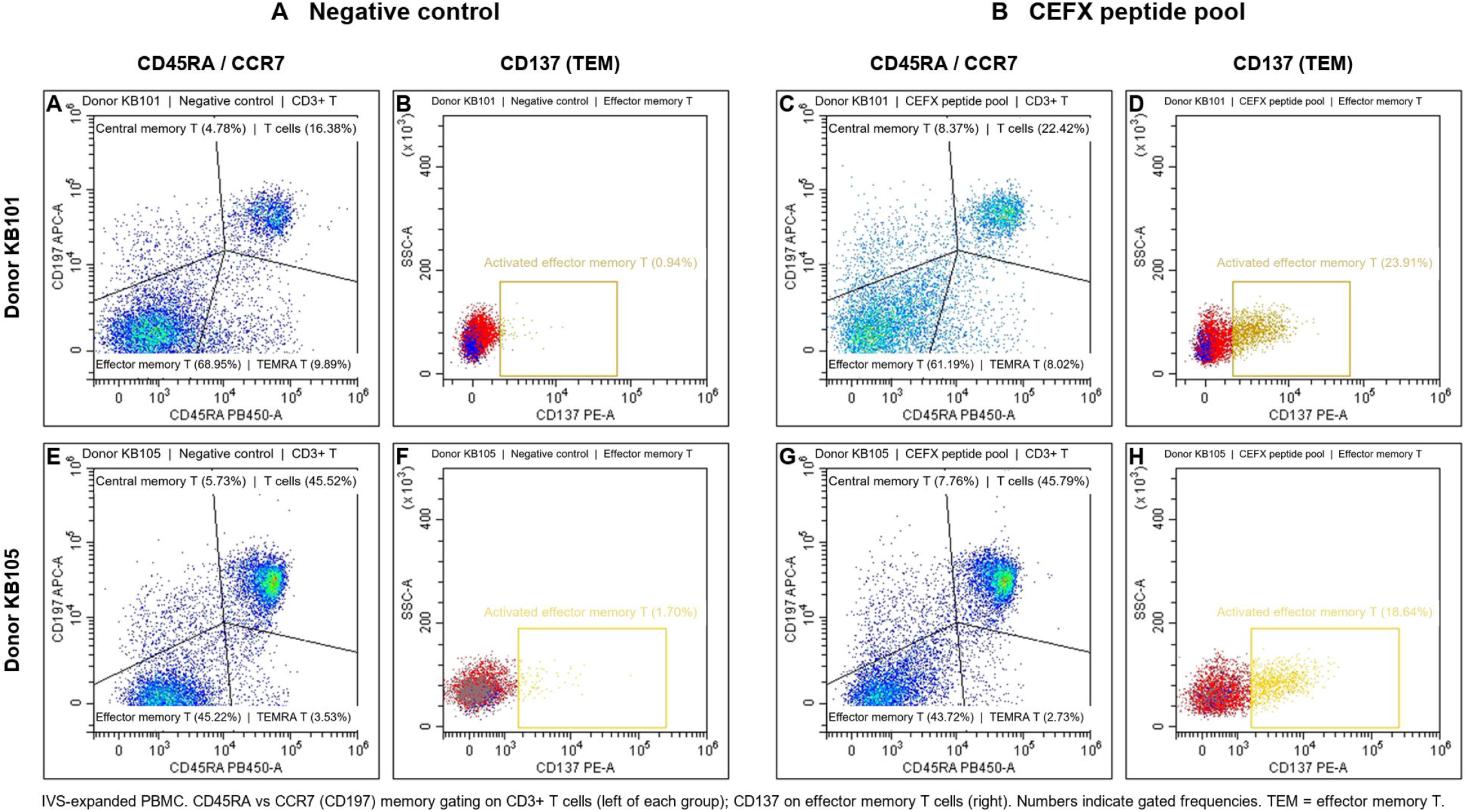
Representative combined post-IVS T-cell memory-phenotype panels for donor KB101 (upper row) and KB105 (lower row) (8 panels). Each donor was tested under negative-control and CEFX peptide pool stimulation conditions; within each condition, the left plot uses CD45RA versus CCR7 (CD197) within CD3+ T cells to define central memory T, effector memory T, TEMRA T and T-cell gates, and the right plot uses CD137 on effector memory T cells (TEM) to define the activated population, with terminology standardized as Activated effector memory T. Numbers inside gates are the corresponding cell frequencies. A distinct activated effector memory population appeared after CEFX pool stimulation compared with negative control (see Section 3.1). The full set of memory-phenotype single plots for both donors is provided in Supplementary Figures S1 and S2.

**Table 1.** Paired ex vivo (short-term stimulation) and post-IVS ICS results for donor KB113.

| **Condition** | **CD8+ TNF-α+ (%)** | **CD8+ IFN-γ+ (%)** | **CD4+ TNF-α+ (%)** | **CD4+ IFN-γ+ (%)** | **CD4+ IL-4+ (%)** | **CD4+ IL-13+ (%)** |
|---|---|---|---|---|---|---|
| Ex vivo, negative control | 0.07 | 0.07 | 0.00 | 0.03 | 0.01 | 0.00 |
| Ex vivo, CEFX | 0.26 | 0.23 | 0.05 | 0.07 | 0.06 | 0.02 |
| Ex vivo, positive control | 29.89 | 31.52 | 43.08 | 23.91 | 9.84 | 0.00 |
| Post-IVS, negative control | 0.32 | 0.03 | 0.01 | 0.02 | 0.02 | 0.00 |
| Post-IVS, CEFX | 7.94 | 5.91 | 0.03 | 0.02 | 0.00 | 0.01 |
| Post-IVS, positive control | 35.46 | 13.33 | 65.28 | 7.84 | 0.27 | 0.00 |

*Note.* Frequencies are percentages of the parent CD8+ or CD4+ T-cell population. CD8+ event counts in the three ex vivo conditions were 2844, 3443 and 2024, and in the three post-IVS conditions 6783, 7788 and 2033; the corresponding CD4+ event counts were 9183, 10281, 6737 and 8747, 10607, 3762. Values were transcribed from the original flow cytometry reports.

**Table 2.** Intra-assay precision of post-IVS ICS (3 independent samples, each expanded 3 times, with 3 replicate wells measured after each expansion)

| **Sample group** | **CD8+ IL-2+ CV (%)** | **CD8+ TNF-α+ CV (%)** | **CD8+ IFN-γ+ CV (%)** |
|---|---|---|---|
| Sample 1, group A | 4.33 | 3.01 | 3.05 |
| Sample 2, group A | 12.45 | 7.06 | 7.17 |
| Sample 3, group A | 16.41 | 8.72 | 8.97 |
| Sample 1, group B | 9.95 | 3.21 | 5.00 |
| Sample 2, group B | 2.97 | 7.54 | 5.90 |
| Sample 3, group B | 0.91 | 3.53 | 1.72 |
| Sample 1, group C | 2.83 | 5.99 | 8.11 |
| Sample 2, group C | 9.36 | 0.63 | 4.92 |
| Sample 3, group C | 15.51 | 6.69 | 11.44 |

*Note.* All 27 CV values were ≤30%, range 0.63–16.41%. The cytokine-positive frequencies underlying the raw data were: CD8+ IL-2+ 0.56–1.78%, CD8+ TNF-α+ 3.82–22.17%, CD8+ IFN-γ+ 4.83–13.76%.

**Table 3.** Precision of T-cell memory-subset reporting and 24 h post-staining stability.

| **Sample group** | **Activated EM T / EM T CV (%)** | **Activated EM Tc / EM Tc CV (%)** | **Stability CV, EM T (%)** | **Stability CV, EM Tc (%)** |
|---|---|---|---|---|
| Sample 1, group A | 11.43 | 9.49 | 11.21 | 10.14 |
| Sample 2, group A | 6.74 | 6.44 | 5.72 | 5.41 |
| Sample 3, group A | 5.91 | 6.08 | 8.86 | 8.55 |
| Sample 1, group B | 6.74 | 13.08 | — | — |
| Sample 2, group B | 8.41 | 9.39 | — | — |
| Sample 3, group B | 10.08 | 10.14 | — | — |
| Sample 1, group C | 15.49 | 15.23 | — | — |
| Sample 2, group C | 11.96 | 12.55 | — | — |
| Sample 3, group C | 13.75 | 13.08 | — | — |

*Note.* EM = effector memory. The two left-hand columns are intra-assay CVs, range 5.91–15.49%; the two right-hand columns are CVs between immediate and 24 h acquisition, range 5.41–11.21% (determined on group A of each sample).

**Table 4.** Post-staining ICS stability: immediate versus 24 h acquisition.

| **Sample** | **Cytokine readout** | **Immediate mean (%)** | **24 h mean (%)** | **CV (%)** |
|---|---|---|---|---|
| Sample 1 | CD8+ IL-2+ | 1.72 | 1.41 | 11.55 |
| Sample 1 | CD8+ TNF-α+ | 14.92 | 17.63 | 10.17 |
| Sample 1 | CD8+ IFN-γ+ | 11.52 | 11.07 | 6.97 |
| Sample 2 | CD8+ IL-2+ | 0.96 | 0.81 | 12.74 |
| Sample 2 | CD8+ TNF-α+ | 20.68 | 26.41 | 13.65 |
| Sample 2 | CD8+ IFN-γ+ | 9.75 | 12.36 | 14.69 |
| Sample 3 | CD8+ IL-2+ | 0.96 | 1.00 | 12.12 |
| Sample 3 | CD8+ TNF-α+ | 11.15 | 13.89 | 14.45 |
| Sample 3 | CD8+ IFN-γ+ | 7.17 | 9.39 | 17.70 |

*Note.* Means were calculated from the triplicate values in the raw data. All CVs were ≤30%, with no obvious directional drift relative to the immediate-acquisition group.

The CEFX peptide pool (CEFX Ultra SuperStim Pool; the same product as used in our companion article (23)) consists of 15-mer peptides overlapping by 11 amino acids and covering known viral epitopes; two concentrations, 0.1 µM and 0.05 µM, were used during optimization. CMV antigens comprised a pool of five single peptides (CMV 1-5) and the individual peptides CMV-1 (9-mer), CMV-2 (15-mer), CMV-3, CMV-4 (15-mer) and CMV-5 (20-mer); the original well images explicitly annotate the lengths of CMV-1, CMV-2 and CMV-5. The Melan A peptide is a single 10-mer and served as a low-response/negative antigen control in this donor set. Negative-control wells contained medium/DMSO only; anti-CD3 (CD3) served as the positive control; the original well images additionally include a positive-control peptide pool column labeled “CPI” (CPI Antigen Pool, CTL-CPI-001; the same product as used in the companion article (23)). Poly-I:C (a TLR3 agonist) was used as the IVS adjuvant in this study and was evaluated in parallel with CMV stimulation alone under the “CMV + Poly-I:C” condition. It should be noted that Schuhmacher et al. (18) used the TLR3 agonist Poly-ICLC (Hiltonol), which belongs to the same class but is not the same reagent as the Poly-I:C used here; we cite their conclusion only at the mechanistic level that “TLR3 agonists can improve detection of long peptides”.

Reagent sources: CEFX Ultra SuperStim Pool was from JPT Peptide Technologies (catalog PM-CEFX-2); lyophilized peptide was reconstituted in DMSO/PBS to a 10 µM stock, aliquoted, and diluted in CTL-Test™ Medium to working concentrations of 0.1 µM or 0.05 µM. CPI Antigen Pool was from CTL (catalog CTL-CPI-001). The positive control was GMP-grade monoclonal anti-human CD3 antibody OKT3 (Acro Biosystems, catalog GMP-MC0323). Negative-control wells contained medium with the equivalent DMSO concentration. These antigens and controls are the same products as used in our companion article (23).

### 2.3 In Vitro Stimulation and Expansion (IVS)

The IVS protocol was adapted with in-house modifications from short-term antigen-specific T-cell expansion methods described by Chudley et al. (2), Schuhmacher et al. (18) and Tang et al. (20); the overall workflow is shown in Fig. 1. Briefly, cryopreserved PBMC were thawed, washed and rested, then stimulated with peptide antigen (with Poly-I:C added in parallel in some conditions) in IL-2-supplemented medium and maintained for approximately 10–14 days. At the end of culture, cells were harvested, washed, counted, rested overnight in cytokine-free medium, and distributed under a paired same-donor design to IFN-γ ELISpot, multicolor ICS and memory-phenotype analysis. Working concentrations of peptide and IL-2, restimulation time points, culture vessels and medium-change intervals are specified by institutional standard operating procedures.

### 2.4 IFN-γ ELISpot (Paired Sensitivity Comparison)

A CTL 96-well plate pre-coated with anti-human IFN-γ antibody (Human IFN-γ Single-Color Enzymatic ELISPOT Kit, catalog hIFNgp-2M/10 or hIFNgp-2M/2; Cellular Technology Limited, CTL) was used; ex vivo or post-IVS cells from the same donor were added together with peptide or control stimuli in replicate wells; the negative control was medium with the equivalent DMSO concentration and the positive control was an anti-CD3 antibody. After 48 h at 37 °C, 5% CO, detection antibody, streptavidin–alkaline phosphatase and substrate were added sequentially, and dried plates were read on a CTL S6 Universal ImmunoSpot analyzer under counting settings locked in the institutional SOP. Results are expressed as spot-forming units (SFU) per well. Plates, reagents and the reader are the same system as used in our companion article (23).

The paired comparison had two designs. First, a cell-input gradient and expansion-condition comparison (Fig. 3A): ex vivo cells from a single donor were plated at the conventional input (negative control, Melan A, CMV pool, CEFX, CD3; 2–3 replicate wells each) (ex vivo 20w per well; the same for Fig. 3B–D); post-IVS cells were plated under two expansion conditions, “CMV + Poly-I:C stimulation” and “CMV stimulation”, across a gradient of 10w, 5w, 2.5w and 1.25w per well, again with Neg, Melan A, CMV and CEFX rows, plus a separate CD3 positive-control column at the far right; the cell input for that column (2.5w and 5w) is annotated at the right of the figure. Second, a single-peptide deconvolution comparison (Fig. 3B–D): ex vivo cells from three donors (PBMC 109, 111, 114) were plated at 20w per well and tested against Neg, Melan A, the CMV 1-5 pool, CEFX, CPI and CD3; post-IVS cells were plated at 2w, 2.5w or 3w per well and tested against Neg and each CMV single peptide (CMV-1 to CMV-5), CEFX and CD3, with duplicate wells per condition. All well images were generated on the same plate or within the same batch for the paired ex vivo versus post-IVS comparison of a given donor.

The objective of this part was to compare spot density, the lower limit of detection and single-peptide resolution between paired ex vivo and post-IVS samples from the same donor; no independent validation of precision, linearity or lower limit of quantification was performed, and the ex vivo validation has been completed and published separately by our group (23). Because ex vivo and post-IVS wells received different cell inputs — 20w per well ex vivo and 1.25w–10w after IVS — absolute SFU values were not compared statistically across conditions; the sensitivity gain is expressed as directional, paired evidence, namely higher spot counts obtained after expansion with fewer cells seeded per well.

### 2.5 Multicolor ICS and Memory-Phenotype Flow Cytometry

#### T-cell memory-subset analysis

Post-IVS cells were restimulated with a peptide pool or control stimulus for approximately 6 h at 37 °C, 5% CO, and then stained following an established multicolor flow cytometry workflow: after a DPBS wash, cells were stained with a fixable viability dye (Fixable Viability Stain 780) at 2–8 °C in the dark, washed with 2% FBS-DPBS and blocked with Human TruStain FcX, followed by surface lineage and activation/memory marker staining. Antibody clones, fluorochromes and catalog numbers, as well as compensation, detector voltages and the remaining instrument configuration, are specified by institutional standard operating procedures. Peptide-pool-specific changes in memory subsets were reported as the proportion of activated effector memory T cells among effector memory T cells and the proportion of activated effector memory Tc cells among effector memory Tc cells.

The gating hierarchy was FSC-SSC PBMC gate → singlets → live cells → CD3+ T cells → CD4+/CD8+ T cells → activated memory subsets; the target acquisition was 2 × 10^4 CD3+ T cells per sample, or all available cells when fewer were present.

#### ICS

Post-IVS cells were restimulated with a peptide pool or control stimulus for approximately 6 h at 37 °C, 5% CO□in the presence of a protein transport inhibitor (Protein Transport Inhibitor [Containing Brefeldin A], BFA), and then stained following an established multicolor ICS workflow: after a DPBS wash, cells were stained with a fixable viability dye (Fixable Viability Stain 780) at 2–8 °C in the dark, washed with 2% FBS-DPBS and blocked with Human TruStain FcX; after surface lineage staining and a wash, cells were fixed/permeabilized with the Cytofix/Cytoperm™ Kit and washed with 1× Perm/Wash before intracellular cytokine staining. The intracellular panel covered IFN-γ, TNF-α, IL-2, IL-4, IL-5 and IL-13. Antibody clones, fluorochromes and catalog numbers, as well as compensation, detector voltages and the remaining instrument configuration, are specified by institutional standard operating procedures. Reported parent populations were CD8+ T cells (CD8+ TNF-α+, CD8+ IFN-γ+, CD8+ IL-2+) and CD4+ T cells (CD4+ TNF-α+, CD4+ IFN-γ+, CD4+ IL-2+, CD4+ IL-4+, CD4+ IL-5+, CD4+ IL-13+).

The gating hierarchy was FSC-SSC PBMC gate → singlets → live cells → CD3+ T cells → CD4+/CD8+ T cells → cytokine-positive populations; all available cells were acquired per sample. The flow cytometer was a Beckman Coulter DxFLEX, and data were acquired and analyzed with CytExpert for DxFLEX (Version 2.0.0.283). A viability dye was included because omitting it has been shown to overestimate antigen-specific responses by up to twofold (8). Reporting draws on MIFlowCyt and MIATA recommendations where applicable (10,11).

### 2.6 ICS Analytical Validation Parameters and Acceptance Criteria

The following acceptance criteria were prespecified in our laboratory testing SOP and are not verbatim transcriptions of any single publication: the intra-assay CV ≤30% precision limit refers to the human 8-color ICS validation framework (8) and the flow cytometry standardization consensus (13); the positive-control threshold (≥3 × the negative control and an absolute difference ≥0.05%) was set by the laboratory; and the 8-color ICS qualification study by Donaldson et al. was conducted in rhesus macaques (a non-human primate model) and serves only as a preclinical parallel reference (4):

#### Precision

For each ICS and memory-subset readout, the intra-assay CV must be ≤30% in at least 2/3 of donor samples.

#### Specificity

The frequency of cytokine-positive CD4+ or CD8+ T cells in positive-control wells must be ≥3 × the corresponding negative-control value, with an absolute difference ≥0.05%.

#### Post-staining stability

For each ICS and memory-subset readout, the CV between immediate acquisition and acquisition after 24 h must be ≤30%.

#### Sensitivity gain

Fold changes in antigen-specific signal between short-term ex vivo stimulation and post-IVS readouts were calculated per donor and per cytokine; on the ELISpot side a semi-quantitative comparison was made from paired well images of the same donor, and SFU readings for key wells are reported.

Descriptive statistics (mean, SD, CV, range) and fold-change calculations were performed in Microsoft Excel.

## 3. Results

### 3.1 IVS Increases the Antigen-Specific Signal Detected by ICS

The most complete quantitative comparison comes from paired ICS in donor KB113 (Table 1). After short-term ex vivo stimulation, CEFX-specific CD8+ TNF-α+ and CD8+ IFN-γ+ frequencies were 0.26% and 0.23%, only marginally above the negative controls (both 0.07%). After IVS, the same CEFX specificity reached 7.94% TNF-α+ and 5.91% IFN-γ+ CD8+ T cells, approximately 30-fold and 26-fold increases, while post-IVS negative controls remained at 0.32% and 0.03%. Both readouts thus met the prespecified ICS specificity criteria (≥3 × the negative control and an absolute difference ≥0.05%). The CD4+ CEFX response in this donor was absent both ex vivo (TNF-α+ 0.05%, IFN-γ+ 0.07%) and after IVS (0.03%, 0.02%), which indicates that the expanded CEFX response was predominantly CD8-mediated.

Representative flow-cytometric dot plots for donor KB113 (CD8+ TNF-α and CD8+ IFN-γ; negative control versus CEFX peptide pool stimulation; ex vivo versus post-IVS) are shown in Fig. 2. Post-IVS CD8+ IFN-γ function dot plots for donors KB101 and KB105 show increased cytokine-positive frequencies after CEFX pool stimulation compared to negative control (Fig. 4). Furthermore, memory-phenotype dot plots revealed a distinct activated effector memory population (Fig. 5).

### 3.2 IVS Increases the Antigen-Specific Signal Detected by ELISpot

#### Amplification of a weak-positive signal and the plating gradient (Fig. 3A)

In a CMV-weak-positive donor, direct ex vivo testing gave 1–7 SFU/well for the negative control, 1–3 SFU/well for the Melan A single peptide, 55–72 SFU/well for the CMV pool (weak positive), 285–312 SFU/well for CEFX and 32–148 SFU/well for CD3 (spots already confluent). After IVS, under both the “CMV + Poly-I:C” and “CMV” expansion conditions, the CMV row gave 168–1612 SFU/well and the CEFX row 105–948 SFU/well; according to the annotations accompanying the original well images, CMV reached approximately 800 SFU/well at 5w and approximately 1000 SFU/well at 10w, i.e., approximately 11–18-fold above the ex vivo 55–72 SFU/well. On the other hand, the Neg and Melan A rows remained at 0–6 SFU/well across all gradients and both conditions after expansion. Notably, even when the cell input was reduced to 1.25w per well after expansion (only a small fraction of the ex vivo input, which was 20w), clearly discernible signals persisted in the CMV and CEFX rows (157–217 and 105–144 SFU/well, respectively); the signal enhancement was thus not caused by seeding more cells but by an increased antigen-specific response frequency per cell.

#### Single-peptide resolution (Fig. 3B, 3D)

In two CMV-positive donors, IVS not only amplified the signal but also resolved responses that ex vivo could only be observed as a pooled-peptide signal into a single-peptide hierarchy. For PBMC 111, the ex vivo CMV 1-5 pool gave 118–138 SFU/well (moderate response), with CEFX 152–177, CPI 160–182 and CD3 491–525 SFU/well; after expansion at inputs of 2w and 2.5w per well, CMV-1 gave 510–692, CMV-2 520–637, CMV-3 520–572, CMV-4 253–316 and CMV-5 only 57–109 SFU/well, with negative control 14–20, CEFX 401–457 and CD3 386–507 SFU/well. For PBMC 109, the ex vivo CMV 1-5 pool gave only 55–59 SFU/well (weak positive); after expansion at 3w and 2w, CMV-2 (101–251 SFU/well) and CMV-5 (95–260 SFU/well) were the dominant single peptides, CMV-1, 3 and 4 gave 14–67 SFU/well, negative control 8–52 SFU/well and CD3 424–826 SFU/well. In both donors, wells with lower input (2w–2.5w) did not lose the dominant single-peptide signals as cell numbers decreased; rather, the lower background made the strong/weak gradient easier to discern. *Maintenance of specificity (Fig. 3C).* PBMC 114 was annotated in the original records as a “CMV 1-5-negative individual”: the ex vivo CMV 1-5 pool gave only 2 SFU/well, whereas CEFX 41–47, CPI 253–279 and CD3 650–849 SFU/well on the same plate were positive, confirming normal responsiveness of the cells and that the negative classification was specific to the CMV antigen. After IVS at 2w and 3w per well, CMV-1 to CMV-5 each gave 0–2 SFU/well, CEFX 2–5 SFU/well, negative control 0 SFU/well, while the CD3 positive control remained at 101–319 SFU/well. Thus, 10–14 days of antigen-driven expansion did not convert this donor’s CMV-negative status to positive, nor did it raise negative-control wells to a level that could be scored positive.

Taken together across the four paired well-image sets, IVS increased the detectable sensitivity of ELISpot by approximately 10–20-fold and simultaneously conferred two capabilities that ex vivo readouts cannot provide: stronger signal with fewer cells seeded, and resolution of moderate/weak pooled-peptide responses into a single-peptide immunodominance hierarchy.

### 3.3 Intra-Assay Precision of Multicolor ICS

Intra-assay precision was evaluated in three independent samples, each subjected to three independent expansions with three replicate CEFX-stimulated wells measured after each expansion, yielding 27 ICS readings covering CD8+ IL-2+, CD8+ TNF-α+ and CD8+ IFN-γ+ frequencies (Table 2). All 27 CV values were ≤30%, ranging from 0.63% to 16.41%. The largest CV occurred for IL-2, the lowest-frequency readout (up to 16.41%, frequency range 0.56–1.78%); TNF-α and IFN-γ had frequency ranges of 3.82–22.17% and 4.83–13.76%, with corresponding CVs of ≤8.97% and ≤11.44%. Thus, these results meet the prespecified criterion of “CV ≤30% in at least 2/3 of samples for each readout” (see Section 2.6).

### 3.4 Precision of T-Cell Memory-Subset Reporting

Precision of memory-subset reporting was likewise acceptable (Table 3). Across nine expansion measurements from three independent samples, the CV for the proportion of activated effector memory T cells was 5.91–15.49% and that for the proportion of activated effector memory Tc cells was 6.08–15.23%, all ≤20% and better than the prespecified ≤30% criterion. These findings indicate that, when the composition of the post-IVS cell population changes, reporting the relative metric “proportion of activated cells within the effector memory population” is more robust than reporting absolute frequencies.

### 3.5 Post-Staining 24 h Stability

Delayed acquisition was assessed by re-acquiring the same batch of stained samples after 24 h (Table 4 and the right-hand columns of Table 3). ICS CVs between immediate and 24 h acquisition were 6.97–17.70% and memory-subset CVs 5.41–11.21%, all within the ≤30% criterion, which indicates no obvious directional drift relative to the non-delayed group.

### 3.6 Influence of IVS Conditions and of Peptide Length, Dose and Adjuvant

Optimization experiments compared CEFX at 0.1 µM versus 0.05 µM, IL-2 support, and CMV stimulation with or without Poly-I:C (Fig. 1, Fig. 3A); in Fig. 3A the “CMV + Poly-I:C” and “CMV” expansion conditions gave consistently strong signals across all input gradients. Furthermore, the design compared CMV peptides of different lengths (9-mer, 15-mer, 20-mer) and Melan A (10-mer) against the 15-mer overlapping CEFX pool, because minimal epitopes and long peptides differ in their dependence on antigen processing (18). Because the frequency of antigen-presenting cells declines during culture, short peptides generally restimulate post-IVS CD8+ T cells more effectively than long peptides (16); TLR3 agonists (e.g., Poly-ICLC) can improve the detection of long peptides (18). Our use of a 15-mer overlapping peptide pool plus Poly-I:C is consistent with these observations.

## 4. Discussion

### 4.1 Principal Findings

Our findings revealed three principal points in a surrogate-antigen system in healthy donors. First, 10–14 days of antigen-driven expansion increased the detection sensitivity of both readouts: on the ELISpot side, 55–72 SFU/well in a CMV-weak-positive donor rose to approximately 800–1000 SFU/well after expansion (approximately 10–20-fold), achieved with substantially fewer cells seeded per well after expansion (as low as 1.25w in Fig. 3A; from 20w ex vivo down to 2w–3w in Fig. 3B–D); on the ICS side, CEFX-specific CD8+ cytokine frequencies increased 26–30-fold (Table 1). The fold changes from the two platforms are of the same order of magnitude and are consistent with each other. Second, the sensitivity gain did not come at the cost of specificity: in the CMV-pool-negative PBMC 114, all CMV single peptides remained at 0–2 SFU/well after expansion while the CD3 positive control on the same plate stayed at 101–319 SFU/well; Melan A-negative and Neg wells remained at 0–6 SFU/well across all post-expansion gradients; and post-IVS ICS negative controls stayed at CD8+ TNF-α+ ≤0.32% and CD8+ IFN-γ+ 0.03%. Third, multicolor ICS, whose advantage is phenotypic resolution, met prespecified precision and stability criteria in the post-IVS matrix: intra-assay CV ≤16.41%, memory-subset CV ≤15.49% and 24 h stability CV ≤17.70%. In addition, expansion resolved moderate/weak responses that ex vivo could only be read as a pooled-peptide signal into a rankable single-peptide immunodominance hierarchy (Fig. 3B, 3D), which is of direct value for epitope confirmation in individualized neoantigen vaccines.

### 4.2 Relationship to the Moderna and BioNTech Immunogenicity Strategies

In this study, we provide operational sensitivity data and establish an analytical framework for a practice already in pivotal clinical development. The phase 1 KEYNOTE-603 program at Moderna combined direct ex vivo IFN-γ ELISpot with “ICS on restimulated, in vitro–expanded cells” to demonstrate de novo and enhanced neoantigen-specific CD4+ and CD8+ responses (7); the subsequent phase 2b KEYNOTE-942 trial showed clinical benefit for the same vaccine (21). The BioNTech autogene cevumeran program used ex vivo ELISpot to define immune responders in pancreatic cancer (17,19) and, in advanced solid tumors, added two weeks of IVS, more than doubling the number of detected neoantigen responses (105 versus 45 in 15 paired patients) and revealing responses in four patients whose T cells were undetectable ex vivo (12). Our approximately 10–20-fold (ELISpot) and 26–30-fold (ICS) gains are of the same order as these reports and fall within published short-term IVS expansion ranges: in the CIMT-CIP harmonization study, short-term in vitro culture expanded ELISpot readouts by a mean of 185-fold, but with very large variance (2). However, a distinction should be drawn: a separate report describes an approximately 11.7-fold gain in detection sensitivity when anti-CD28 and IL-2 co-stimulation is added during the ELISpot assay itself (20); this is signal amplification within the detection system and does not involve 10–14 days of cell expansion, so the two should not be merged into a single magnitude range. Notably, the key phenotypic conclusions in both clinical programs ultimately rested on flow-cytometric ICS, while ex vivo ELISpot handled screening and responder definition; our data show that expansion benefits both substantially, and the single-peptide resolution shown in Fig. 3B, 3D suggests that post-IVS ELISpot can also yield information approaching “epitope confirmation”, serving as a low-cost screening step ahead of ICS phenotypic readouts.

### 4.3 What IVS Can and Cannot Rescue

The CIMT-CIP multicenter study raised an important caveat: antigen-specific T cells present at low or undetectable ex vivo frequencies cannot be reproducibly recovered after IVS, and IVS simultaneously raises background substantially, with inter-laboratory CVs up to 84.6% (2). Our results are consistent with the “specificity” half of that caveat but do not overturn it. Marked expansion occurred only in donors whose responses were already detectable ex vivo; the CMV-pool-negative donor remained negative after IVS, and its normal CD3 positive control excluded “cellular unresponsiveness” as an alternative explanation. We therefore do not claim that IVS can convert a true negative into a positive, nor that it can reliably rescue responses below the ex vivo detection limit. A more accurate statement is that IVS expands a pre-existing, low-but-detectable antigen-specific T-cell repertoire into a range that can be robustly quantified and resolved phenotypically and at the single-peptide level. Importantly, this distinction matters clinically: if a vaccinated individual who was ex vivo negative becomes positive after IVS, the result should be interpreted as “a primed T-cell repertoire is present” and preferably confirmed by orthogonal structural methods (pMHC multimers or TCR sequencing) as recommended for immunomonitoring (2,10). In the BioNTech study, post-IVS responses were indeed accompanied by pMHC multimer, mass cytometry and TCR sequencing evidence (12).

### 4.4 Sources of Variability Requiring Operational Control

This validation and the literature together point to three sources of variability, each matched to a specific control measure. *(i) Expansion batch.* For the same donor, harvest cell yield and population composition differ between batches. Batch effects remain the primary concern for longitudinal monitoring: every analytical batch should include a common reference sample, normalized stimulation conditions and a fixed IVS duration. In Fig. 3A the two expansion conditions (CMV ± Poly-I:C) show similar trends across the same input gradient, indicating that the condition difference is smaller than the effect of expansion itself. *(ii) Background.* IVS increases spontaneous IFN-γ production (2); in our well images, post-expansion Neg wells were 0–20 SFU/well (0–6 in Fig. 3A) and Melan A 0–6 SFU/well, and post-IVS ICS negative controls were also low (CD8+ IFN-γ+ 0.03%), but a cross-donor, cross-batch distribution of negative controls has not yet been established. *(iii) Gating and viability staining.* A multicenter standardization study showed that centralized gating can reduce inter-laboratory ICS CV by 5–20% (13), and that omitting the viability dye can overestimate responses by up to twofold (8); both are written into our recommended SOP. Our intra-assay CV (≤16.41%) is better than the inter-laboratory CV of 17–44% reported by Maecker et al. (13). Donaldson et al. reported overall variability of approximately 20–40% in an 8-color ICS qualification in rhesus macaques (4), used here only as a non-human-primate preclinical parallel reference; the human validation framework remains that of Horton et al. (8).

### 4.5 Regulatory and Clinical Flow Cytometry Perspective

Chinese guidance recommends at least two complementary immunological assays for therapeutic cancer vaccines (14); China’s Technical Guideline for Clinical Trials of Vaccines (15) and FDA, EMA and WHO guidance require characterization of cell-mediated immunity (5,6,22). The platform described here yields, from a single expanded PBMC preparation: a functional counting readout (ELISpot, extendable to single-peptide resolution); a phenotypic and polyfunctionality readout (ICS: IFN-γ, TNF-α, IL-2, IL-4, IL-5, IL-13 in CD4+ and CD8+ subsets); and a differentiation readout (activated effector memory T and Tc subsets). ELISpot is sensitive and well established but counts without phenotyping; ICS provides phenotype and polyfunctionality and is key to answering “which T-cell subset, in which functional state, is responding”. Together they form a complete immunogenicity evidence chain (8).

### 4.6 Limitations

This was a method-development study using viral and tumor-associated surrogate antigens in healthy donors; the subjects were neither vaccine recipients nor patients with tumor-specific neoantigens, and the magnitude and phenotype of vaccine-induced responses may differ. The sample size was small and not all donors were HLA typed. On the ELISpot side, the sensitivity conclusion is a semi-quantitative judgment based on paired well-image SFU readings; cell inputs per well differed between experiments (ex vivo 20w, post-expansion 1.25w–10w), absolute SFU were not compared directly across conditions, and the fold changes are order-of-magnitude estimates; the complete ex vivo validation data required for regulatory use of this platform are reported elsewhere (23). Moreover, in Fig. 3C the CEFX wells of this CMV-negative donor were lower after expansion than ex vivo (2–5 versus 41–47 SFU/well), suggesting that after specific expansion, depletion of non-specific T cells may have reduced the positive-control result. On the ICS side, no post-IVS-specific lower limit of quantification was established, pMHC multimers or TCR sequencing were not included as orthogonal controls, no multicenter harmonization study was performed, and post-staining stability was evaluated only to 24 h. It is imperative to recognize these limitations; thus, prospective validation in longitudinal samples from therapeutic vaccine trials, ideally with paired ex vivo, post-IVS and multimer/TCR-seq readouts, warrants further investigation.

## 5. Conclusions

Overall, in a surrogate-antigen system in healthy donors, 10–14 days of in vitro stimulation expanded the detection sensitivity of both IFN-γ ELISpot and multicolor ICS by approximately one order of magnitude (approximately 10–20-fold for ELISpot and 26–30-fold for ICS). On the ELISpot side, a CMV-weak-positive signal was raised from 55–72 to approximately 800–1000 SFU/well with fewer cells seeded, and a pooled-peptide response was resolved into a single-peptide immunodominance hierarchy, without converting CMV-negative individuals to positive. Multicolor ICS, whose strength is phenotypic resolution, simultaneously met prespecified criteria for intra-assay precision, memory-subset precision and 24 h post-staining stability. Provided that the acquisition time window is fixed, gating is unified and reporting follows MIATA/MIFlowCyt, this combination can serve as a transferable workflow for cellular immunogenicity monitoring in therapeutic cancer vaccine and immuno-oncology trials, supporting standardization of sample handling and reporting in multicenter studies; the registration-grade bioanalytical validation of the ELISpot platform has been reported separately (23). This rationale is consistent with the immunogenicity strategies of the Moderna mRNA-4157 and BioNTech autogene cevumeran programs.

## Acknowledgments

The authors thank the donors and laboratory staff who participated in sample collection and assay execution. The study was approved by the ethics committee described in Section 2.1 and conducted under written informed consent; all donor identifiers were de-identified.

## Author Contributions (CRediT)

Min Tang supervised the experimental work and established the assays; Jiaona Guang, Ming Ni, Ziwei Zhang, Tong Yan and Yikun Zhang performed the IVS and flow cytometry (ICS) experiments and acquired data; Xiaoliang Zhai, Hongxu Cao, Pengyang Fan, Ning Zhang, Xueting Cheng and Zhen Zhang performed the IVS and ELISpot experiments and acquired data; Lijie Jiang was responsible for project management and coordination; Zhenyuan Cui was responsible for ethics approval, informed-consent documentation and regulatory compliance; Kaitong Li conceived and supervised the study, drafted the manuscript and completed the final scientific review. All authors have read and approved the final manuscript and accept responsibility for all aspects of the work.

## Data Availability

De-identified aggregate data supporting the conclusions of this article are presented in Tables 1–4, Figs. 2–5 and the supplementary figure panels. Raw flow cytometry reports, experimental records and protocols are archived at the testing organization in accordance with institutional standard operating procedures and applicable retention requirements; requests for data access may be submitted to the corresponding author and are subject to ethical and contractual constraints.

## Generative AI Use Disclosure

Generative AI tools were used only for language polishing of the manuscript text; all analyses, scientific content and conclusions were performed and verified by the authors.

