## Supplementary figures and images for "An IVS-based sensitization workflow for clinical trial immunomonitoring: detection sensitivity of IFN-γ ELISpot and multicolor ICS with fit-for-purpose characterization of ICS"

### Supplementary Figures S1

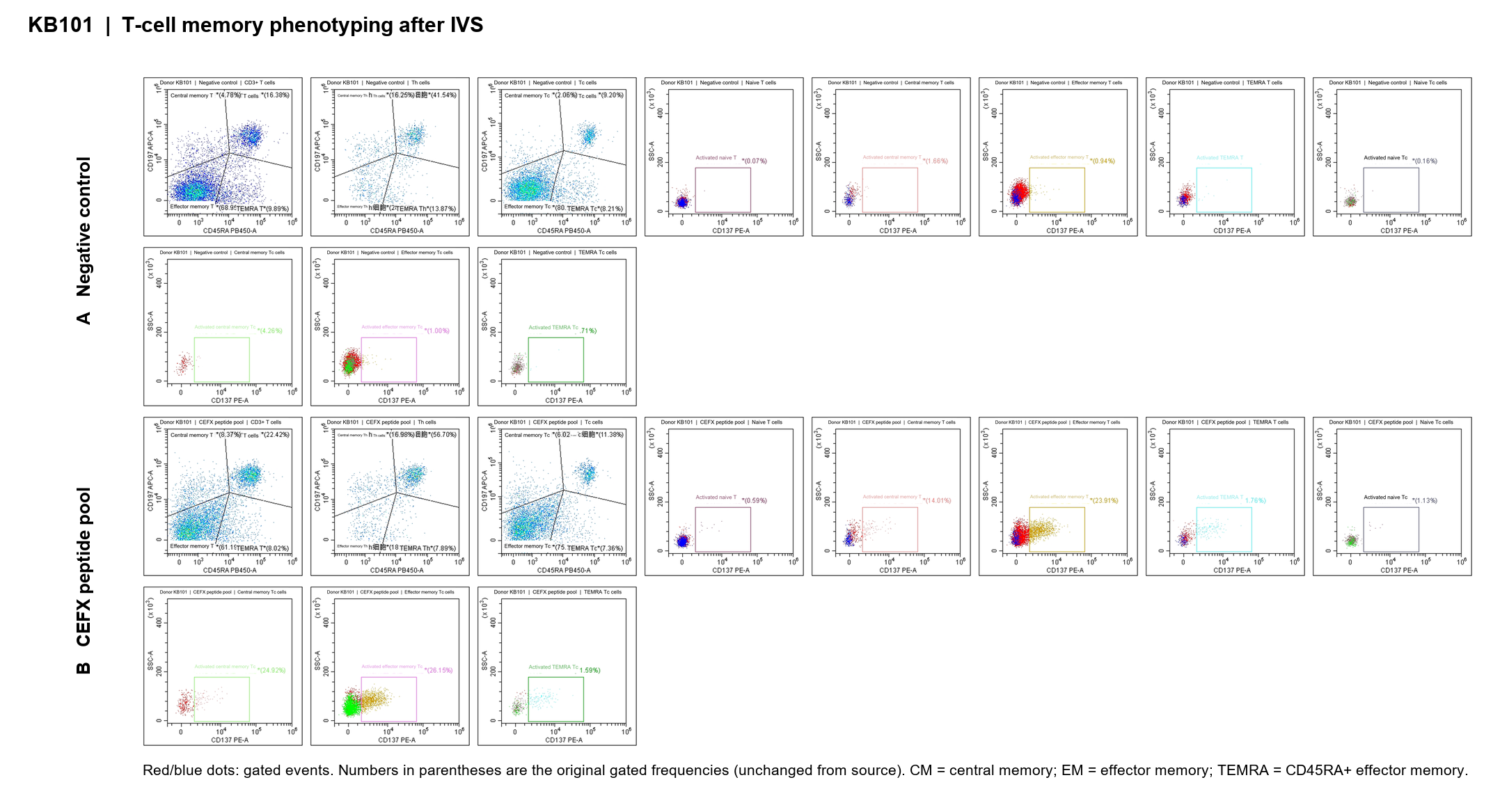

### Supplementary Figures S2

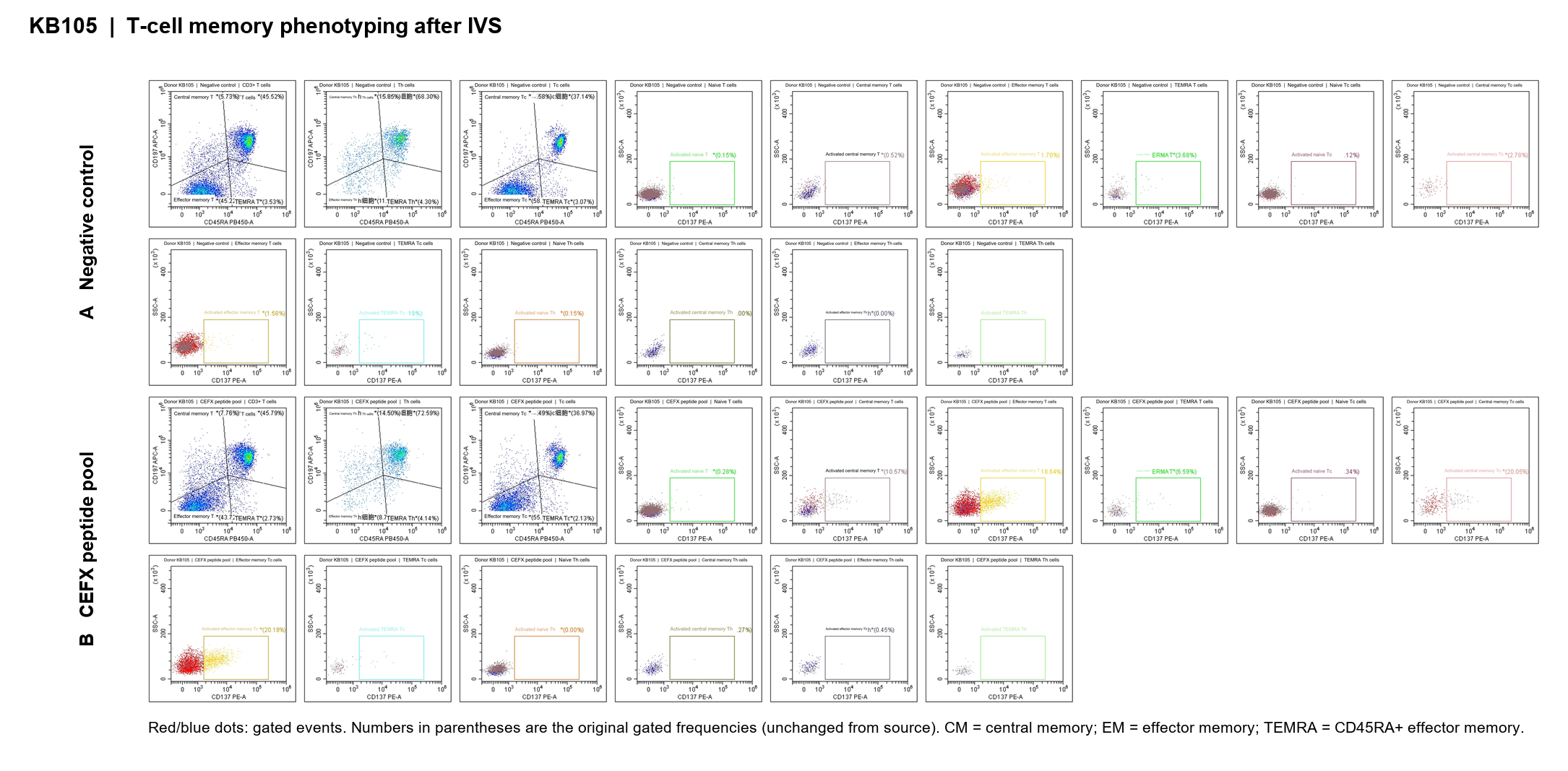
